# Association of Common Infections With Accelerated Epigenetic Aging in the Baltimore Epidemiologic Catchment Area Study Follow-Up

**DOI:** 10.64898/2026.12.14.26370420

**Authors:** David W. Sosnowski, Chunyu Liu, William W. Eaton, Nan-ping Weng, Luigi Ferrucci, Robert H. Yolken, Adam P. Spira, Brion S. Maher

## Abstract

We examined whether seropositivity to five common, persistent infections was associated with epigenetic age acceleration in older adults from the population-based Baltimore Epidemiologic Catchment Area Study. Data were drawn from waves 4 (2003–2004) and 5 (2016–2022). Multivariable linear models were used to assess whether seropositivity to Toxoplasma gondii (TOX), cytomegalovirus (CMV), Epstein–Barr virus (EBV), Herpes Simplex Virus Type-1 (HSV-1), and Varicella zoster virus (VZV) is associated with GrimAge and PhenoAge acceleration, and DunedinPACE, within and across two timepoints. Greater cumulative seropositivity across infections was associated with faster DunedinPACE at both timepoints and, in some instances, with GrimAge acceleration. Seropositivity to CMV was associated with faster GrimAge acceleration at both timepoints and faster PhenoAge acceleration at the latter timepoint. Repeated HSV-1 seropositivity across timepoints predicted faster DunedinPACE. Findings suggest common, persistent infections may contribute to biological aging and warrant prospective examination of downstream functional and clinical aging outcomes.

## Introduction

The United States’ aging population is growing at its fastest rate since the late 1800s. This growth is largely driven by baby boomers (born between 1946 and 1964) who entered retirement age (65+) starting in 2011 and now account for approximately 1 in 6 persons in the U.S.^1^ Although older Americans are living longer, aging naturally weakens the immune system, making older adults highly susceptible to infections. Further, most older adults are already living with at least one chronic health condition (e.g., heart disease, diabetes),^2^ placing considerable strain on the U.S. healthcare system. Thus, identifying links between environmental exposures (e.g., infection history) and markers of biological aging in older adults is of considerable importance to public health.

The aging process is complex, with significant alternations at the cellular, subcellular, and nuclear levels. Prior research has identified nine “hallmarks of aging,” which include genomic instability, telomere attrition, epigenetic alterations, loss of proteostasis, deregulated nutrient sensing, mitochondrial dysfunction, cellular senescence, stem cell exhaustion, and altered intercellular communications.^3^ Epigenetic alterations, including DNA methylation, have emerged as widely used biological markers of aging. Patterns of DNA methylation are altered over time, due to both intrinsic (e.g., epigenetic drift) and extrinsic processes (e.g., environmental pollutants, social stressors).^4^ Researchers have identified age-specific DNA methylation changes throughout the genome, which are either consistent across cell and tissue types or tissue-specific.^5^ This led to the development of first-generation epigenetic clocks, which reflect subsets of CpG sites whose methylation pattern correlates strongly with chronological age. Subsequent clocks (e.g., PhenoAge,^6^ GrimAge,^7^ DunedinPACE)^8^ have been developed that reflect environmental exposures and predict disease and mortality risk.

Epigenetic clocks are useful markers of aging for several reasons. First, these clocks strongly correlate with chronological age, independently of other biological markers (e.g., telomere attrition), suggesting they capture a unique aspect of aging.^9,10^ Second, associations with these clock estimates can be adjusted for chronological age to quantify age acceleration. This is useful considering chronological age advances linearly, but rates of biological aging may vary as a function of time and environmental conditions. A metric of biological aging serves as an interpretable marker of aging and age-related exposures when predicting health outcomes and aging-related disease risk. Indeed, a substantial body of evidence demonstrates links between numerous environmental exposures (e.g., pollutants, social stressors) and epigenetic age acceleration.^11,12^ Recently, a history of exposure to common infections (e.g., herpes simplex virus type 1 [HSV-1] and cytomegalovirus [CMV]) has been linked to aging-related outcomes (e.g., cognitive impairment) – including in the cohort used for this analysis^13^ – and may have a similar impact on biological aging.^14–16^

As individuals age, the adaptive immune system becomes less efficient, with older adults more likely to experience central nervous system (CNS) reactivation of pathogens present in the body.^17^ This age-related reactivation can trigger the body’s pathogen-clearing immune response, which, through processes such as pro-inflammatory signaling, which may influence the epigenome.^17^ Indeed, researchers have shown that chronic, low-grade inflammation in the elderly due to infectious agents, termed “inflamm-aging,”^18^ is associated with accelerated epigenetic aging (measured via Horvath’s clock) in older adults.^15^ Recent studies of SARS-CoV-2 infection in older adults also found that infection status and severity were associated with accelerated epigenetic aging, specifically accelerated Hannum age, Horvath skin age, GrimAge, and PhenoAge.^19^ Studies of HIV infection also demonstrate a strong association with accelerated epigenetic aging (measured via multiple epigenetic clocks).^20^ Despite this growing line of evidence linking inflammation and infectious agents to epigenetic age and age acceleration, there is limited research on how common infections, particularly those that remain persistent in the CNS, influence epigenetic age acceleration in older adults.^12,16,21^ Understanding this link is highly relevant to public health, given the prevalence of these infectious agents. Moreover, these infections are potentially preventable or treatable and may therefore be modifiable risk factors for physiologic aging acceleration, with potential implications for healthy aging more broadly.

The goal of the current study was to examine whether seropositivity to five common infections – HSV-1, CMV, Epstein Barr virus (EBV), varicella zoster virus (VZV), and Toxoplasma gondii (TOX) – is associated with accelerated epigenetic age in a sample of older adults from a population-based cohort with five waves of data spanning over 40 years. Specifically, we examined: (1) the association of infection seropositivity at Wave 4 (*M*_age_ = 54 years) with epigenetic age acceleration at Wave 4; (2) the association of infection seropositivity at Wave 5 (*M*_age_ = 69 years) with epigenetic age acceleration at Wave 5; (3) the association of consistent infection seropositivity across Waves 4 and 5 with epigenetic age acceleration at Wave 5.

## Methods

### Cohort and Participants

Data for this analysis were obtained from the Baltimore, MD, site of the Epidemiologic Catchment Area (ECA) study.^22^ In 1981, 3,481 East Baltimore residents aged ≥18 years were enrolled and completed in-person interviews.^23^ There have since been five follow-up assessments, conducted in 1982 (Wave 2), 1993–1996 (Wave 3), 2003–2004 (Wave 4), 2016–2022 (Wave 5), and 2021-2026 (Wave 5.5). We recently completed data collection for Wave 5.5; data are not yet available. This analysis used infection and DNA methylation data from Waves 4 and 5 of the ECA, when participants were, on average, 54 years old and 69 years old, respectively. This study was approved by the Johns Hopkins University Internal Review Board, and informed consent was obtained from all participants.

### Measurement of Infection

Immunoglobin G (IgG) antibodies to HSV-1, CMV, EBV, VZV, and TOX were measured in stored blood using microplate solid-phase enzyme-linked immunosorbent assays (ELISAs), following previously described methods.^24^ If serum IgG levels were in the highest quartile based on the distribution of IgG serum levels measured in control subjects, they were considered elevated (i.e., seropositive). Since most infections with HSV-1 or TOX occur during childhood, the presence of antibodies to these agents in older adults are likely indications of reactivation. IgG class antibodies are the main antibodies that arise following infection. They are generated by plasma cells following the processing of antigens and circulate in the blood. They appear weeks after the initial infection and persist for several years. In the case of persistent infections (e.g., HSV-1, TOX), their levels are enhanced by reactivation of the organisms and regeneration of the antibodies.

### DNA Methylation Measurement and Epigenetic Age Calculation

DNA was isolated from whole blood of 448 samples, and bisulfite-treated DNA was run on the Illumina Infinium MethylationEPIC v2.0 BeadChip at the Johns Hopkins University Center for Inherited Disease Research (CIDR). The *minfi* R package^25^ was used to process raw Illumina image files into functionally normalized beta values.^26^ Cell composition of CD4+, CD8+, natural killer cells, monocytes, granulocytes, and B cells were estimated based on the method described in Houseman et al.^27^ and validated in prior analyses with these data.^28^ Two samples were dropped due to inconsistency between predicted and observed sex, and probes with low intensity and those known to cross-hybridize were excluded.^29^ A total of 446 samples and 908,118 probes passed quality control and were available for analysis.

Epigenetic age acceleration was calculated using steps outlined on the Clock Foundation DNA Methylation Age Calculator website (https://dnamage.clockfoundation.org/). Briefly, functionally normalized beta values were subset to those CpG probes necessary for generation of various epigenetic clocks provided by the online calculator (n = 94,394). A sample annotation file, containing the tissue source, sex, and chronological age of participants was also provided to obtain age acceleration estimates. The resulting file included multiple estimates of epigenetic age and age acceleration, two of which we focus on in this analysis: PhenoAge,^6^ and GrimAge.^7^ Age acceleration was calculated by regressing each epigenetic age value on chronological age; the resulting residuals reflect faster age acceleration (positive values) or slower age acceleration (negative values) compared with the average level expected for individuals of the same chronological age, and were used as the dependent variable in subsequent analyses. We separately calculated DunedinPACE^8^ estimates for the samples. These values reflect an individual’s pace of biological aging in a calendar year, with values >1 indicating aging more than 1 year within a calendar year. Herein, we use the phrase “pace of aging” to reflect the DunedinPACE estimates.

### Other Measures

Participants’ sex (male or female), race, and chronological age were collected in standardized interviews. Participants were asked to select one or more of the following race categories: American Indian or Alaskan Native, Asian, Native Hawaiian or Other Pacific Islander, Black or African American, White or Caucasian, or to specify another race. They were also asked to indicate whether they were of Hispanic, Latino, or Spanish origin to capture ethnicity. For analyses, race was categorized as Non-Hispanic White versus Other (i.e., all other race/ethnicity combinations).

### Statistical Methods

We first generated descriptive statistics for study variables and compared the number of positive antibody tests (0-5) with demographic covariates using chi-squared and Kruskal-Wallis tests. We then tested cross-sectional associations between history of infection exposure at Wave 4 and Wave 5, separately, with epigenetic age acceleration at that wave. Specifically, we examined the association between total number of infectious exposures (0-5) (and each exposure individually) with three estimates of epigenetic age acceleration at the same timepoint: PhenoAge, GrimAge, and DunedinPACE. This resulted in 18 models at each wave (36 total). We then tested the longitudinal association between frequency of exposure (i.e., 0 = seropositivity at neither wave; 1 = seropositivity at either wave; 2 = seropositivity at both waves) and epigenetic age acceleration at Wave 5 (18 additional models). Since we view our analyses as exploratory and hypothesis-generating, we opted not to correct for multiple testing, which may obscure a meaningful signal.^30^

We also conducted a series of sensitivity analyses in which we re-ran models using the infection exposure summary score, excluding the VZV antibody test from the count. Infection rates from VZV have declined substantially since the VZV vaccine was introduced in 2006, yet most adults currently carry antibodies.^31^ Thus, positive antibody tests may reflect VZV vaccination rather than infections. The goal of these sensitivity analyses was to determine whether the presence of VZV antibody tests introduced bias in the association between infection exposure and epigenetic age acceleration.

## Results

Among all participants, EBV seropositivity was most common (83.9%), followed by HSV-1 (65.7%), CMV (59.6%), VZV (21.5%), and TOX (21.5%) (Table 1). Most participants had between two and four positive antibody tests across both waves, and only 3 had zero positive tests. The number of positive antibody tests differed by race at Wave 4 (*χ*^2^ = 12.84, df = 4, *p* = 0.02), and Wave 5 (*χ*^2^ = 14.09, df = 5, *p* = 0.01), with a greater proportion of non-White participants represented as the number of positive antibody tests increased. Additionally, older age was associated with a greater number of positive tests at both waves (*p*’s < .001).

**Table 1.** Participant Characteristics at Waves 4 and 5 by Number of Positive Antibody Tests.

| Positive antibody tests (Wave 4) | Zero<br>(*N* = 3) | One<br>(*N* = 25) | Two<br>(*N* = 65) | Three<br>(*N* = 59) | Four<br>(*N* = 20) | Five<br>(*N* = 9) | *p* |
|---|---|---|---|---|---|---|---|
| Sex |  |  |  |  |  |  |  |
| Male | 1 (33.3%) | 11 (44%) | 41 (63%) | 42 (71%) | 13 (65%) | 8 (89%) | 0.09 |
| Female | 2 (66.7%) | 14 (56%) | 24 (37%) | 17 (29%) | 7 (35%) | 1 (11%) |  |
| Race |  |  |  |  |  |  |  |
| White | 2 (66.7%) | 21 (84%) | 48 (74%) | 31 (53%) | 15 (75%) | 4 (44%) | **0.02** |
| Non-White | 1 (33.3%) | 4 (16%) | 17 (26%) | 28 (47%) | 5 (25%) | 5 (56%) |  |
| Age (years) |  |  |  |  |  |  |  |
| Mean (SD) | 49.9 (2.6) | 49.3 (7.2) | 52.0 (6.9) | 56.2 (9.2) | 55.6 (9.7) | 62.1 (9.1) | **< .001** |
| Median [min, max] | 50.3 [47.0, 52.3] | 47.2 [41.6, 73.0] | 50.8 [41.5, 68.7] | 54.5 [42.8, 81.1] | 54.0 [42.8, 76.3] | 60.1 [45.1, 73.6] |  |
| Positive antibody tests (Wave 5) | Zero<br>(*N* = 0) | One<br>(*N* = 2) | Two<br>(*N* = 31) | Three<br>(*N* = 75) | Four<br>(*N* = 93) | Five<br>(*N* = 58) | *p* |
| Sex |  |  |  |  |  |  |  |
| Male | - | 2 (100%) | 16 (52%) | 45 (60%) | 65 (70%) | 42 (72%) | 0.15 |
| Female | - | 0 (0%) | 15 (48%) | 30 (40%) | 28 (30%) | 16 (28%) |  |
| Race |  |  |  |  |  |  |  |
| White | - | 2 (100%) | 26 (84%) | 54 (72%) | 56 (60%) | 29 (50%) | **0.01** |
| Non-White | - | 0 (0%) | 5 (16%) | 21 (28%) | 37 (40%) | 29 (50%) |  |
| Age (years) |  |  |  |  |  |  |  |
| Mean (SD) | - | 69.3 (5.6) | 64.3 (6.1) | 66.7 (6.9) | 69.6 (8.0) | 71.9 (8.0) | **< .001** |
| Median [min, max] | - | 69.3 [65.3, 73.3] | 62.8 [55.5, 78.4] | 65.3 [56.2, 93.9] | 68.8 [56.5, 93.2] | 71.9 [56.4, 91.7] |  |

*Note*. N at Wave 4 = 181; N at Wave 5 = 259

### Infections and Epigenetic Age Acceleration at Wave 4

Results from cross-sectional analyses testing the association between infection exposure and epigenetic age acceleration at Wave 4 are presented in Figure 1 and Table 2. After adjustment for chronological age, sex, race, and estimated cell composition, there was no evidence that total infection exposure count is associated with GrimAge acceleration (B = −0.48; 95% Confidence Interval (CI) = −0.30, 1.25; *p* = 0.22), PhenoAge acceleration (B = 0.12; 95% CI = −0.78, 1.02; *p* = 0.80), or Pace of Aging (B = 0.01; 95% CI = −0.002, 0.03; *p* = 0.09). However, when excluding VZV from the count, infection total was associated with accelerated Pace of Aging (B = 0.02; 95% CI = 0.003, 0.04; *p* = 0.02) – equivalent to approximately two weeks of accelerated aging in a calendar year. In addition, a positive CMV antibody test was associated with faster GrimAge acceleration (B = 2.03; 95% CI = .026, 3.80; *p* = 0.03). A positive antibody test for HSV-1 was also associated with accelerated Pace of Aging (B = 0.05; 95% CI = 0.02, 0.09; *p* < 0.001). No other associations were statistically significant (see Table 2).

**Figure 1.**
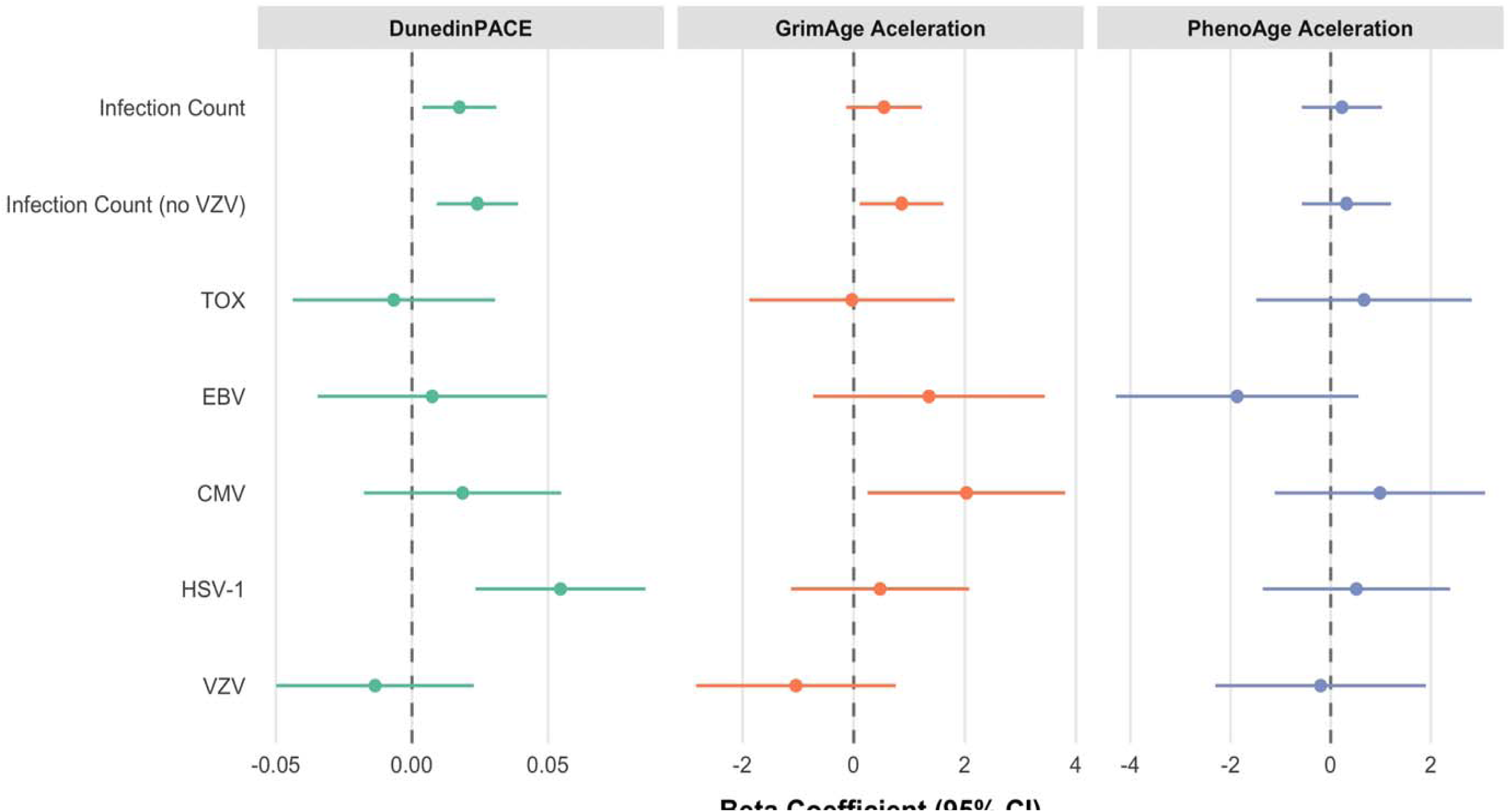
Association of Wave 4 Infection and Wave 4 Epigenetic Age Acceleration

**Table 2.** Cross-sectional Association of Infection Status and Epigenetic Age Acceleration at Wave 4 (Mean Age = 54 years)

|  | GrimAge Acceleration |  | PhenoAge Acceleration |  | DunedinPACE |  |
| Infection Variable | Beta [95% CI] | *p*-value | Beta [95% CI] | *p*-value | Beta [95% CI] | *p*-value |
|---|---|---|---|---|---|---|
| Infection Count | 0.48 [-0.30, 1.25] | 0.22 | 0.12 [-0.78, 1.02] | 0.80 | 0.01 [-0.002, 0.03] | 0.09 |
| Infection Count (no VZV) | 0.84 [-0.02, 1.70] | 0.05 | 0.19 [-0.83, 1.20] | 0.72 | **0.02 [0.003, 0.04]** | **0.02** |
| TOX | -0.04 [-1.88, 1.80] | 0.97 | 0.70 [-1.44, 2.85] | 0.52 | -0.01 [-0.04, 0.03] | 0.73 |
| EBV | 1.36 [-0.72, 3.43] | 0.20 | 1.88 [-4.30, 0.54] | 0.13 | 0.01 [-0.04, 0.05] | 0.73 |
| CMV | **2.03 [0.26, 3.80]** | **0.03** | 0.93 [-1.17, 2.34] | 0.38 | 0.02 [-0.02, 0.05] | 0.32 |
| HSV-1 | 0.48 [-1.12, 2.08] | 0.55 | 0.48 [-1.39, 2.34] | 0.62 | **0.05 [0.02, 0.09]** | **<0.001** |
| VZV | -1.04 [-2.83, 0.75] | 0.25 | -0.17 [-2.27, 1.93] | 0.88 | -0.01 [-0.05, 0.02] | 0.47 |

*Note*. N = 181. TOXO = toxoplasma gondii; EBV = Epstein-Barr virus; CMV = Cytomegalovirus; HSV-1 = Herpes Simplex virus-1; VZV = Varicella Zoster virus. Bolded cells denote significant results at *p* < 0.05. All models adjusted for chronological age, sex (male/female), race (Non-Hispanic White/Other), and estimated cell composition.

### Infections and Epigenetic Age Acceleration at Wave 5

Results from cross-sectional analyses of the association between infection exposure and epigenetic age acceleration at Wave 5 are presented in Figure 2 and Table 3. Total infection exposure count was associated with accelerated Pace of Aging (B = 0.02; 95% CI = 0.01, 0.03; *p* = 0.01) – approximately one week of accelerated aging in a calendar year. This association persisted after removing VZV from the exposure count (B = 0.02, 95% CI = 0.01, 0.03, *p* = 0.003). Similarly, HSV-1 seropositivity at Wave 5 was associated with accelerated Pace of Aging (B = 0.03; 95% CI = 0.01, 0.05; *p* = 0.01) at Wave 5. Further, EBV seropositivity was associated with *slower* PhenoAge acceleration (B = −4.94; 95% CI = −9.34, −0.55; *p* = 0.03). No other associations were statistically significant.

**Figure 2.**
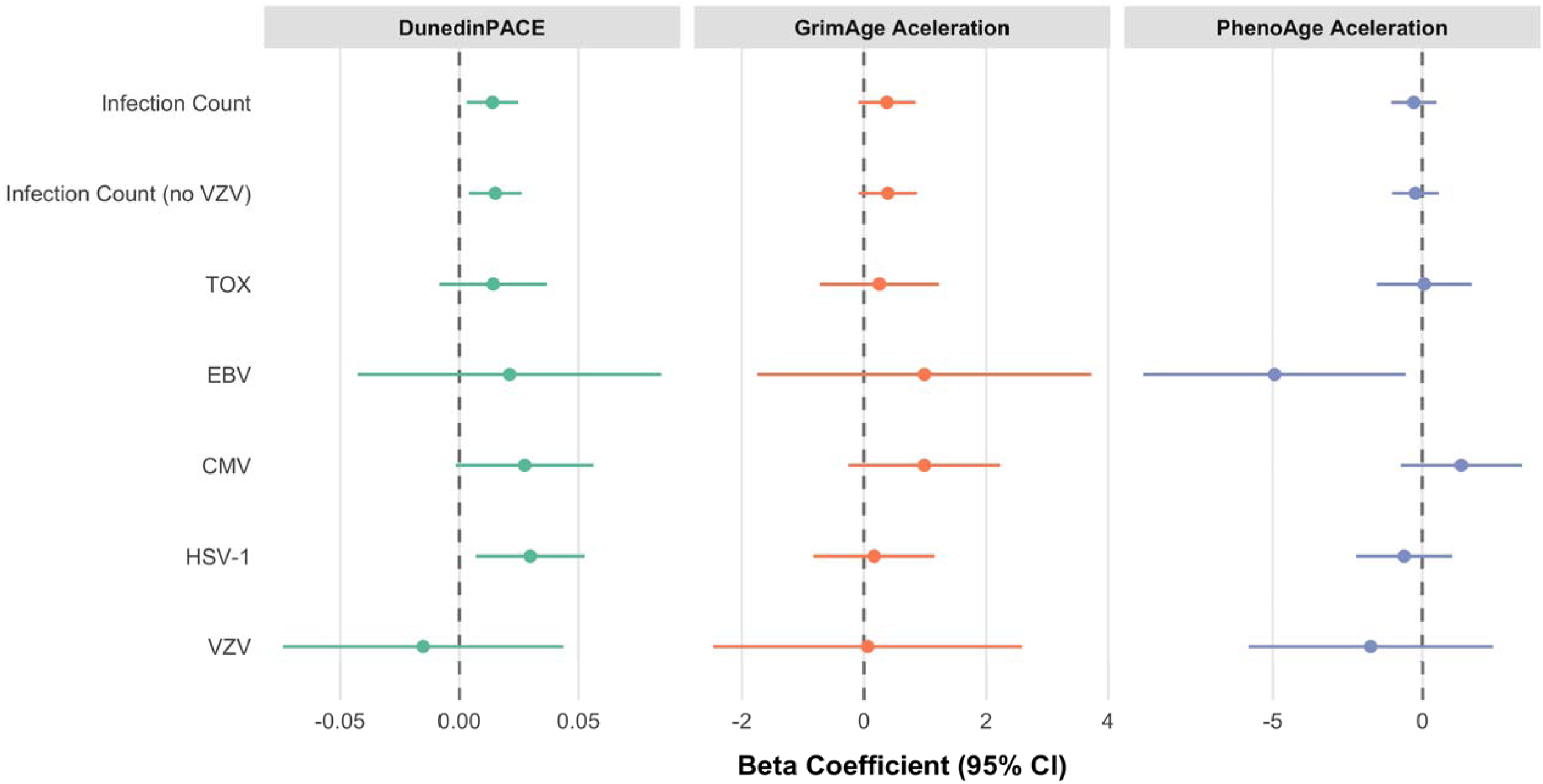
Association of Wave 5 Infection and Wave 5 Epigenetic Age Acceleration

**Table 3.** Cross-sectional Association of Infection Status and Epigenetic Age Acceleration at Wave 5 (Mean Age = 69 years)

|  | GrimAge Acceleration |  | PhenoAge Acceleration |  | DunedinPACE |  |
| Infection Variable | Beta [95% CI] | *p*-value | Beta [95% CI] | *p*-value | Beta [95% CI] | *p*-value |
|---|---|---|---|---|---|---|
| Infection Count | 0.33 [-0.19, 0.85] | 0.21 | -0.18 [-1.02, 0.67] | 0.68 | **0.02 [0.01, 0.03]** | **0.01** |
| Infection Count (no VZV) | 0.35 [-0.19, 0.89] | 0.20 | -0.11 [-0.99, 0.78] | 0.81 | **0.02 [0.01, 0.03]** | **0.003** |
| TOX | 0.25 [-0.72, 1.23] | 0.61 | 0.07 [-1.51, 1.65] | 0.93 | 0.01 [-0.01, 0.04] | 0.22 |
| EBV | 0.99 [-1.75, 3.73] | 0.48 | **-4.94 [-9.34, -0.55]** | **0.03** | 0.02 [-0.04, 0.09] | 0.52 |
| CMV | 0.99 [-0.26, 2.24] | 0.12 | 1.31 [-0.72, 3.33] | 0.21 | 0.03 [0.01, 0.05] | 0.06 |
| HSV-1 | 0.17 [-0.83, 1.16] | 0.74 | -0.61 [-2.21, 1.00] | 0.46 | **0.03 [0.01, 0.05]** | **0.01** |
| VZV | 0.06 [-2.47, 2.60] | 0.96 | -1.72 [-5.82, 2.37] | 0.41 | -0.02 [-0.07, 0.04] | 0.61 |

*Note*. N = 259. TOX = toxoplasma gondii; EBV = Epstein-Barr virus; CMV = Cytomegalovirus; HSV-1 = Herpes Simplex virus-1; VZV = Varicella Zoster virus. Bolded cells denote significant results at *p* < 0.05. All models adjusted for chronological age, sex (male/female), race (Non-Hispanic White/Other), and estimated cell composition.

### Infections at Waves 4-5 and Wave 5 Epigenetic Age Acceleration

We present results reflecting tests of frequent (i.e., seropositivity at both timepoints) infection exposure from Waves 4 and 5 with epigenetic age acceleration at Wave 5 in Figure 3 and Table 4. For individual infections, participants received a score of 0 (seronegativity at both timepoints), 1 (seropositivity at either timepoint), or 2 (seropositivity at both timepoints). Total infection exposure count (i.e., frequent infection) reflects the sum across these scores. As can be seen in Figure 3, total infection exposure count was associated with faster GrimAge acceleration (B = 0.39, 95% CI = 0.05, 0.74, *p* = 0.03); this association persisted with exclusion of VZV (*B* = 0.46, 95% CI = 0.10, 0.81, *p* = 0.01). Similarly, total infection exposure count was associated with accelerated Pace of Aging (B = 0.01, 95% CI = 0.01, 0.02, *p* < 0.001), a finding which persisted when removing VZV from the count (B = 0.02, 95% CI = 0.01, 0.02, *p* < 0.001). We also found that more frequent seropositivity for CMV antibodies was associated with faster GrimAge (B = 0.86, 95% CI = 0.08, 1.65, *p* = 0.03) and PhenoAge (B = 1.59, 95% CI = 0.35, 2.82, *p* = 0.01) acceleration at Wave 5. Lastly, more frequent seropositivity of HSV-1 antibodies was associated with accelerated Pace of Aging (B = 0.02, 95% CI = 0.01, 0.04, *p* = 0.004).

**Figure 3.**
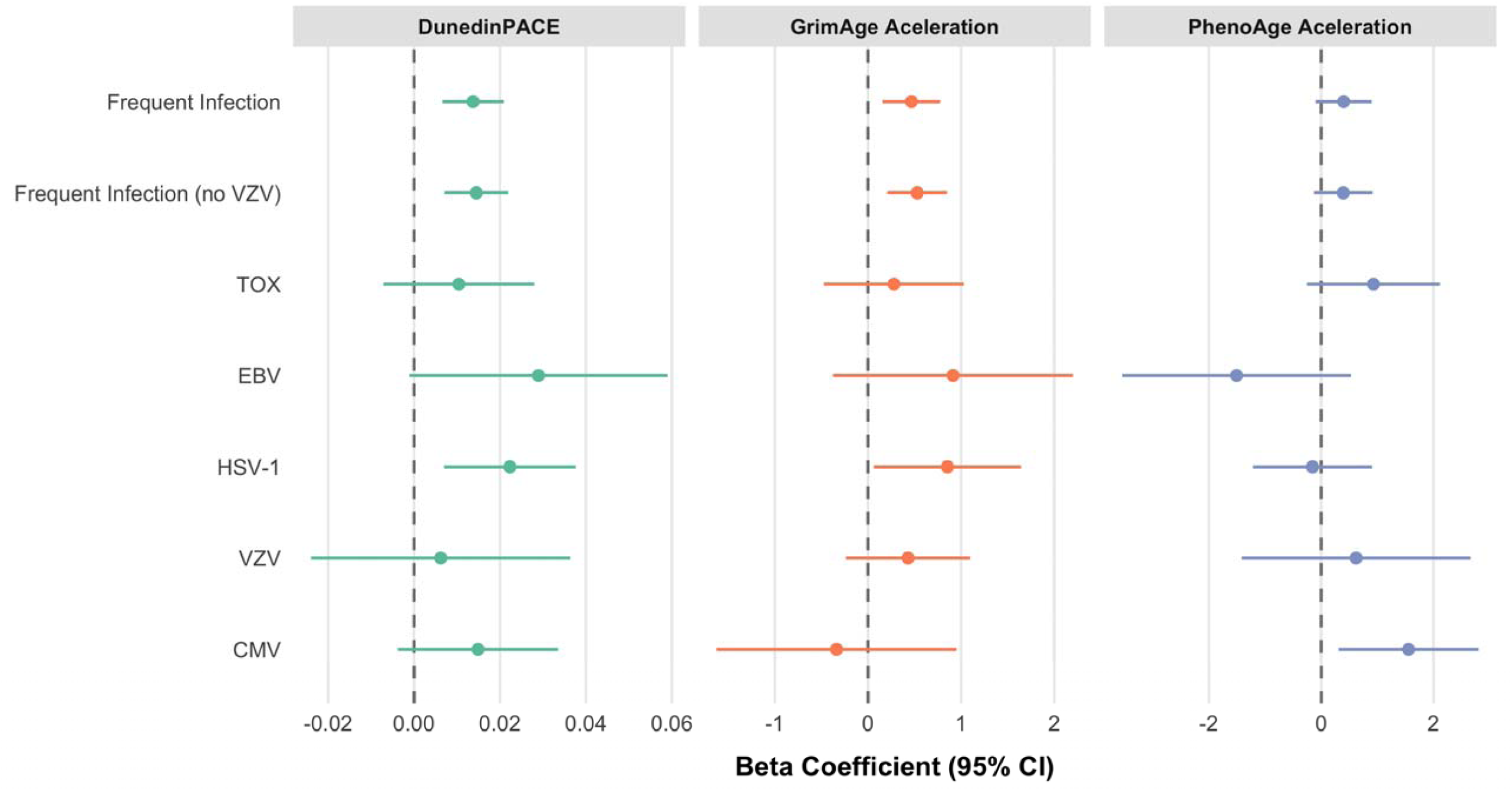
Association of Waves 4-5 Infection and Wave 5 Epigenetic Age Acceleration

**Table 4.** Association of Infection Status Across Waves 4 and 5 with Epigenetic Age Acceleration at Wave 5.

|  | GrimAge Acceleration |  | PhenoAge Acceleration |  | DunedinPACE |  |
| Infection Variable | Beta [95% CI] | *p*-value | Beta [95% CI] | *p*-value | Beta [95% CI] | *p*-value |
|---|---|---|---|---|---|---|
| Frequent Infection | **0.39 [0.05, 0.74]** | **0.03** | 0.41 [-0.14, 0.96] | 0.14 | **0.01 [0.01, 0.02]** | **< 0.001** |
| Frequent Infection (no VZV) | **0.46 [0.10, 0.81]** | **0.01** | 0.40 [-0.17, 0.98] | 0.17 | **0.02 [0.01, 0.02]** | **< 0.001** |
| TOX | 0.28 [-0.45, 1.03] | 0.46 | 0.94 [-0.24, 2.12] | 0.12 | 0.01 [-0.01, 0.03] | 0.24 |
| EBV | 0.93 [-0.36, 2.21] | 0.16 | -1.45 [-3.49, 0.58] | 0.16 | 0.03 [0.00, 0.06] | 0.05 |
| CMV | **0.86 [0.08, 1.65]** | **0.03** | **1.59 [0.35, 2.82]** | **0.01** | 0.02 [-0.003, 0.03] | 0.10 |
| HSV-1 | 0.44 [-0.23, 1.10] | 0.19 | -0.13 [-1.19, 0.93] | 0.81 | **0.02 [0.01, 0.04]** | **0.004** |
| VZV | -0.36 [-1.64, 0.93] | 0.58 | 0.57 [-1.46, 2.60] | 0.58 | 0.01 [-0.03, 0.04] | 0.73 |

*Note*. For each individual infection, scores were coded as 0 = seronegative at Wave 4 and Wave 5, 1 = seropositive at Wave 4 or Wave 5, and 2 = seropositive at Wave 4 and Wave 5. Frequent infection was operationalized as a continuous variable, ranging from 0-10. N = 171. TOX = toxoplasma gondii; EBV = Epstein-Barr virus; CMV = Cytomegalovirus; HSV-1 = Herpes Simplex virus-1; VZV = Varicella Zoster virus. Bolded cells denote significant results at *p* < 0.05. All models adjusted for chronological age (at W5), sex (male/female), race (Non-Hispanic White/Other), and estimated cell composition.

## Discussion

The principal finding of this study is that a greater burden of common, persistent infections was consistently associated with accelerated biological aging, particularly as measured by DunedinPACE, whereas associations with first- and second-generation epigenetic clocks were less consistent. These findings suggest that chronic infectious burden may contribute to ongoing biological aging processes rather than uniformly influencing all dimensions of epigenetic aging. Among the individual pathogens examined, CMV and HSV-1 showed the most consistent associations with accelerated aging, whereas TOX was not associated with any epigenetic aging measure and EBV demonstrated an unexpected, inverse association with PhenoAge acceleration that warrants further investigation. Altogether, these results highlight the prevalence of common, persistent infections in older adults and demonstrate their link to one biological marker of aging.

Our most consistent finding was the positive association between cumulative infection burden and accelerated pace of aging, both within and across study waves. This observation is consistent with the concept of inflammaging,^18,32^ whereby persistent antigenic stimulation contributes to chronic, low-grade inflammation during aging. However, the biological consequences of persistent infection likely extend beyond systemic inflammation alone. Chronic antigenic stimulation promotes repeated activation and remodeling of the immune system, clonal expansion of memory lymphocytes, progressive immunosenescence, and altered immune–metabolic regulation. Together, these processes may impose a sustained biological burden that is captured by measures of biological aging such as DunedinPACE. The stronger association with pace of aging than with the other epigenetic clocks is particularly interesting, as it raises the possibility that persistent infectious burden may primarily influence the dynamic rate at which biological aging is occurring rather than simply the accumulated biological age of an individual.

Regarding individual infection exposures, we found that CMV seropositivity was associated with faster GrimAge acceleration at Wave 4 and faster GrimAge and PhenoAge acceleration at Wave 5. Prior evidence supports an association between CMV infection status and accelerated biological aging, including Horvath Age,^14^ GrimAge^21^ and other, targeted (i.e., gene-specific) methylation clocks.^16^ These findings are biologically plausible given the unique effect of lifelong CMV infection on the aging immune system. CMV seropositivity was also associated with PhenoAge acceleration. The PhenoAge clock incorporates biomarkers related to inflammation (e.g., C-reactive protein; lymphocyte counts). Given the persistence of CMV’s effects over the life course through chronic immune activation, memory T-cell inflation, and progressive immunosenescence,^33^ it is possible that the biological consequences of CMV infection become increasingly salient as individuals enter older adulthood (i.e., >60 years).

We also found that HSV-1 seropositivity was associated with faster pace of aging within and across study waves. Prior work detected an association of HSV-1 seropositivity and GrimAge acceleration, ^21^ but not pace of aging. As with CMV, our sample is substantially older (i.e., median age > 15 years older) than existing studies, possibly contributing to this discrepancy. More likely, however, is the latency and localization of HSV-1. Herpes Simplex Virus type 1 establishes a lifelong, latent infection within the sensory neurons of the trigeminal ganglion in the head and neck. Compared with other infections such as CMV, HSV-1 is localized and requires less immune activation to remain latent.^34^ It is possible that the association of HSV-1 seropositivity with pace of aging reflects either acute reactivation of the virus or a more localized immune impact that contributes to dynamic changes in aging, as opposed to more systemic changes across the immune system. Lastly, HSV-1 is often asymptomatic or clinically mild, so we do not expect a strong association with epigenetic clocks that reflect mortality risk (i.e., GrimAge).

Our only unexpected finding was a strong association of EBV seropositivity with slower PhenoAge acceleration. Although counterintuitive, two main factors could help interpret this result. First, the PhenoAge clock incorporates biomarkers related to immune function, including lymphocyte-associated measures, and EBV resides in B cells, a type of lymphocyte. Although total lymphocyte counts generally decline with age, persistent EBV infection (and reactivation) may result in a more robust pool of lymphocytes, potentially culminating in an epigenetic age estimate that appears to be younger. Alternatively, this finding could be a result of survivorship bias in the ECA cohort. Given the substantial dropout (in part due to old age) over the 40-year study period, persons seropositive for EBV who participated in the study beyond age 60 may represent a subset of individuals who are biologically resilient or who have successfully maintained immune control of persistent EBV infection.

### Strengths and Limitations

Despite strengths of the current study – including measurement of exposure to multiple infections to reflect the infection burden, multiple waves of infection and epigenetic age, and a population-based design – our findings must be viewed within the context of several limitations. First, although we obtained longitudinal measurements of DNA methylation and multiple infections, we did not capture all common infections (e.g., influenza). Moreover, seropositivity reflects prior exposure but does not fully capture infection severity, frequency of reactivation, or cumulative antigenic burden, all of which may differentially influence biological aging. Second, we did not have vaccination status for study participants (e.g., for VZV), and detectable, circulating antibody levels could reflect vaccination rather than infection. Similarly, we do not know when participants were originally exposed to each infection, preventing us from exploring how soon after infection the epigenome is impacted in a manner that is reflected through markers of aging. This information is difficult to accurately ascertain, though, and our evidence spanning two decades demonstrates the persistence of serological evidence of infection, regardless of when it was acquired by an individual. Future studies should also evaluate inflammatory and immune-aging biomarkers to better understand the biological pathways linking persistent infection with accelerated epigenetic aging. Next steps will be to link these acceleration estimates to clinical phenotypes (e.g., frailty) to understand the mechanisms linking infection to aging-related health conditions.

## Conclusion

In this study of a population-based cohort, we found that exposure to common infections and overall infection burden were associated with faster epigenetic aging, particularly accelerated pace of aging. That persistent infectious burden may contribute to biological aging, potentially through chronic immune activation and immune aging, highlights the need to better understand the biological pathways linking persistent infection to accelerated aging. Despite limitations, estimates of epigenetic age acceleration may serve as a valuable tool in understanding the biological consequences of infection burden in older adults. Future studies incorporating additional infections, immune and inflammatory biomarkers, and clinical phenotypes will advance our understanding of mechanisms and identify potential opportunities for interventions that promote healthy aging.

## Data Availability

All data produced in the present study are available upon reasonable request to the authors.

